# Intravenous administration of deuterium-labeled glucose for metabolic MRI of the human brain, heart and liver

**DOI:** 10.64898/2026.12.07.26366213

**Authors:** Sebastian Bauer, Pascal Wodtke, Jonathan R Birchall, Maria J Zamora-Morales, Ashley Grimmer, Elizabeth Latimer, Marta Wylot, Alwin Antony, Abhishekh Ashok, Tomasz Matys, Victor Eze, Ilse Patterson, Ioanna Demetriou, Maria Chondronikola, Mary A McLean, Ferdia A Gallagher

**Author notes:** Corresponding author: Ferdia A. Gallagher, Department of Radiology, Addenbrooke’s Hospital Box 218, Level 5, Hills Road, Cambridge, CB2 0QQ; **Email:**. S.B. and P.W. contributed equally to this work. **Author Contributions:** S.B., P.W., M.W., T.M., M.A.M., and F.A.G. designed research; S.B., P.W., J.R.B., M.J.Z.-M., A.G., E.L., Al.A., Ab.A., T.M., V.E., I.P., and M.A.M. performed research; S.B., P.W., J.R.B., Ab.A., I.D., and M.C. contributed new reagents/analytic tools; S.B., P.W., J.R.B., and M.A.M. analyzed data; and S.B., P.W., T.M., M.A.M., and F.A.G. wrote the paper. **Competing Interest Statement:** NA.

## Abstract

Deuterium Metabolic Imaging (DMI) maps the spatial distribution of glucose metabolism using MRI but currently relies on oral administration of deuterium-labeled glucose, which is slowly and variably absorbed, and produces intense gastric signal that obscures metabolism in adjacent organs. Intravenous administration of glucose could avoid these limitations. We assessed the feasibility of intravenous [6,6’-^2^H_2_]glucose for DMI of the liver, heart and brain at 3 T in a prospective, single-center study of 13 healthy volunteers (mean age±SD: 45±16 years; seven women). Eight grams of glucose were injected intravenously, followed by 60–80 min of deuterium MR spectroscopy and spectroscopic imaging. Glucose signal increased in all three organs after injection, peaking immediately in the liver and heart and then declining. Cerebral metabolism of glucose into glutamine-glutamate (Glx) was visible in all brain studies and increased throughout acquisition (peak ^2^H-Glx: 2.9±0.4 mM). Lactate signal was not resolved separately from lipids in any organ but the combined peak rose 1.2-fold in the brain. Blood glucose did not change significantly after injection (mean change: +0.13 mM). In the brain, the peak signal-to-noise ratios (SNR) for glucose and Glx were approximately 2.5-fold lower than the equivalent SNR for 40 g of oral glucose (n=15), but 2.0-fold higher per gram of glucose for both metabolites. In the liver, peak glucose SNR did not differ significantly from the equivalent SNR using 20–60 g given orally (ratio: 0.97). Intravenous ^2^H-glucose is therefore a feasible alternative route for clinical imaging without significant contamination from gastric signal.

**Significance Statement:** **Intravenous administration of deuterium-labeled glucose facilitates detection of glucose metabolism in the liver, heart, and brain using clinical Deuterium Metabolic Imaging without contamination from gastric signal**. Intravenous injection of 8 g of deuterium-labeled glucose produced detectable ^2^H-glucose signal in the liver, heart and brain of 13 healthy volunteers, with no significant change in blood glucose between the start and the end of the imaging (4.8 vs. 4.9 mM; p = 0.32).

## Introduction

Altered glucose metabolism is a hallmark of numerous diseases including cancer (1), infection, inflammation and diabetes (2). Deuterium Metabolic Imaging (DMI) is an emerging technique that enables *in vivo* assessment of glucose metabolism using deuterium (^2^H) magnetic resonance spectroscopic imaging (MRSI) following administration of deuterated glucose (3). The first human application of DMI was shown in 2018 (4), and the technique has subsequently been translated to clinical field strength and has been applied to both brain (5) and abdominal imaging (6). Early clinical studies demonstrated its potential for metabolic imaging of brain tumors (4,7) and Alzheimer’s disease (8,9).

Previous clinical DMI studies have used the oral administration of deuterium-labeled glucose ([6,6’-^2^H_2_]glucose or ^2^H_2_-glucose). While this approach is simple and convenient, it requires relatively large doses to achieve sufficient signal (typically 40–75 g) which leads to a sharp increase in glucose concentration and insulin secretion, elicits a generalized postprandial response (10), and is expensive. A particular technical problem is that the oral administration results in a very high signal retention within the stomach, which makes metabolism in adjacent organs difficult to quantify due to partial volume effects (11,12), which are exacerbated by the intrinsically coarse spatial resolution of DMI (nominal voxel volume 6.6 mL in the brain and 15.6 mL in the abdomen) owing to the low natural abundance and gyromagnetic ratio of 2H. Gastric uptake of glucose is slow, which prolongs the examination time, and subjects are typically imaged one hour or longer following oral administration. Uptake is also variable between subjects hindering inter-patient comparisons.

Intravenous administration of ^2^H_2_-glucose offers a potential solution to these limitations. It can shorten the time-to-peak of the glucose signal, avoids gastric signal in abdominal imaging, allows baseline and post-dose data to be compared without repositioning the patient, and reduces the amount of labeled glucose required. In this study, we evaluate intravenous administration of 8 g of ^2^H_2_-glucose for DMI in healthy volunteers and demonstrate its feasibility as an alternative to oral administration for assessing metabolism in the brain, heart and abdomen.

## Results

No clinical adverse events were observed following intravenous (i.v.) administration of ^2^H_2_-glucose. Blood glucose, measured before injection and after imaging (83 ± 14 min after the start of injection, range 56–105 min), remained at physiological levels (pre: 4.8 ± 0.4 mM; post: 4.9 ± 0.5 mM). The mean change (n = 13) was +0.13 mM (95% CI: −0.15 to +0.41 mM; range −0.5 to +1.1 mM; paired t-test p = 0.32; Figure 1B). Heart rate, mean arterial pressure and oxygen saturation were also unchanged (SI Appendix: Figure S1 and Table S3).

**Figure 1.**
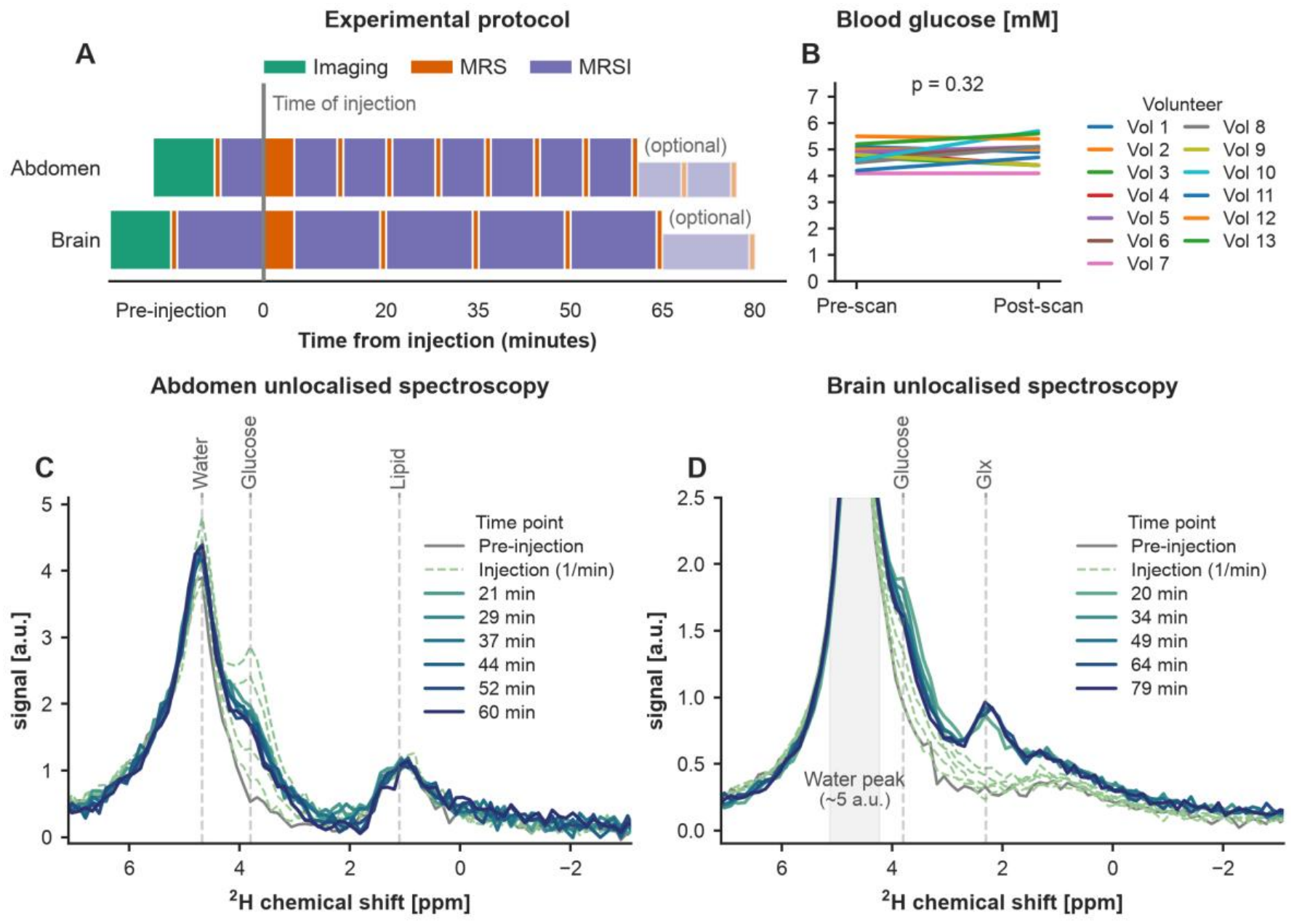
**(A)** Schematic of the scan protocol for abdominal and brain acquisition, illustrating the timing of anatomical imaging (green), unlocalized MR spectroscopy (MRS; orange), and MR spectroscopic imaging (MRSI; purple) relative to the time of injection. **(B)** Blood glucose concentrations [mM] before and after the imaging (n = 13; paired t-test p = 0.32). **(C, D)** Phased unlocalized ^2^H-MR spectra from the abdomen (**C**, Volunteer 3) and brain (**D**, Volunteer 7) at multiple time points during the protocol, highlighting the time course of the metabolites including the formation of ^2^H-Glx in the brain.

### Abdomen

The unlocalized spectra acquired from the entire sensitive area of the coil demonstrated ^2^H_2_-glucose signal which gradually increased during injection (Figure 1C) and reached its maximum immediately after the injection finished. Spectra from individual voxels extracted from both the liver (n = 6) and heart (n = 5) revealed a distinct ^2^H-glucose peak adjacent to the ^2^H-water peak after injection, which decreased consistently following the completion of the injection (Figure 2). The ^2^H-glucose time courses (Figure 3B, E) showed a steady decline over the following hour in both organs.

**Figure 2.**
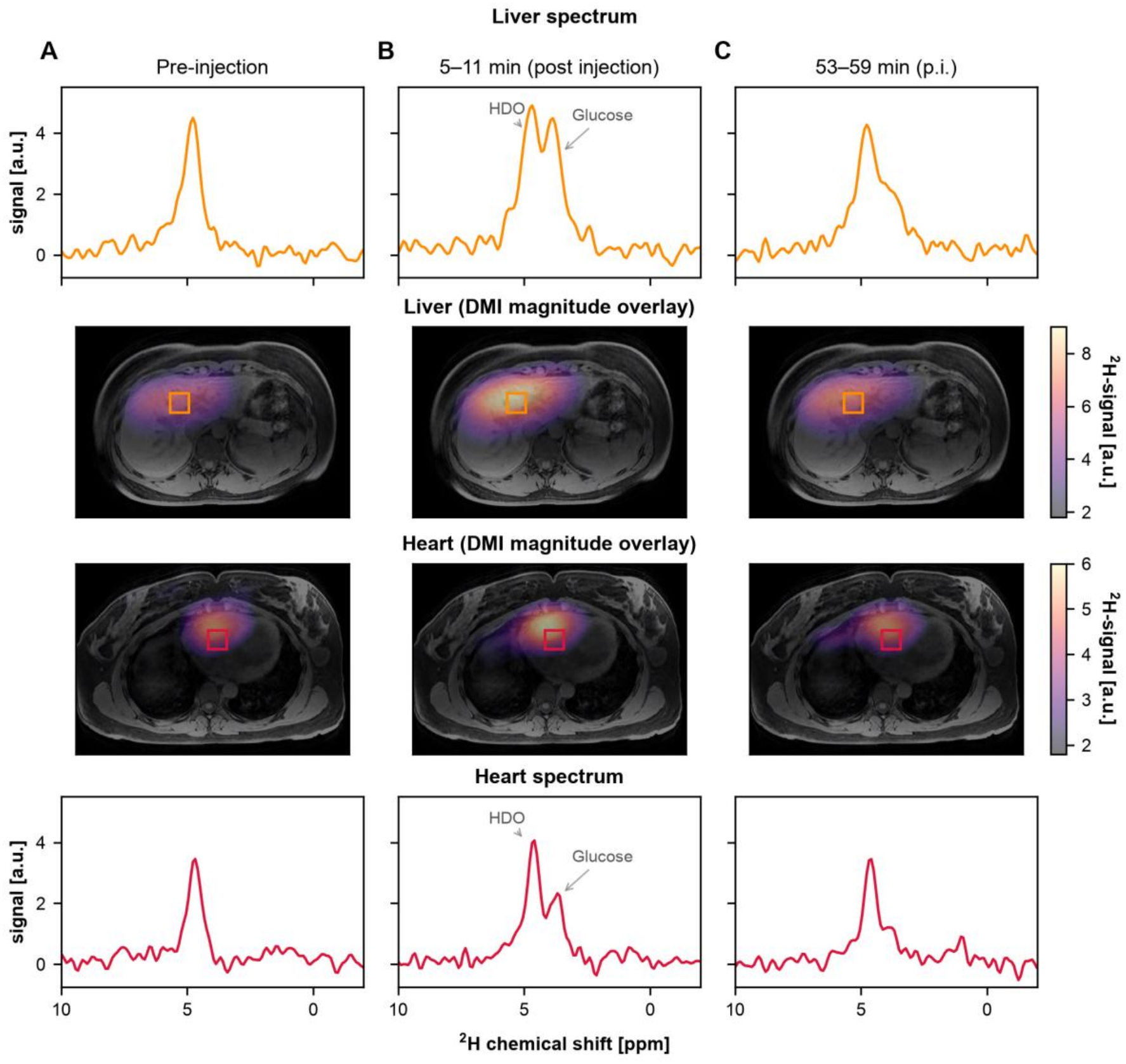
Axial overlay of deuterium metabolic imaging (DMI) magnitude images on T_1_w images with voxel position overlay and zero-filled, line-broadened and phased single voxel spectra from the liver and heart of a healthy woman aged 36–40 years (Volunteer 3): **(A)** pre-injection (natural abundance deuterium); **(B)** 5–11 min post-injection; and **(C)** 53–59 min post-injection (p.i.).

**Figure 3.**
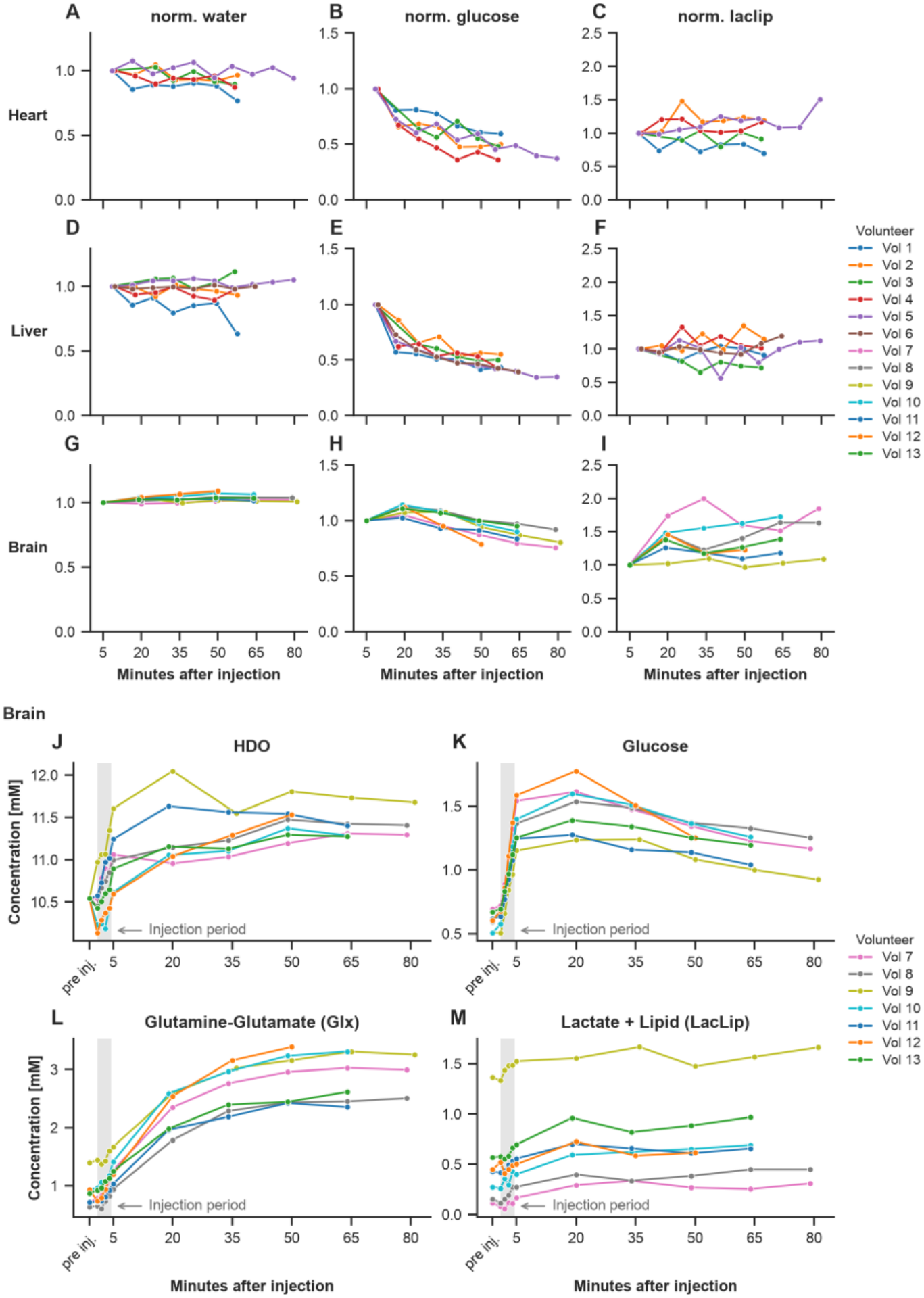
(A–I) Normalized deuterium-labeled signals from the three organs as derived from AMARES fitting of the regional spectroscopy from the abdomen and the unlocalized spectroscopy from the brain. Signal intensities were normalized to the first timepoint following injection for water, glucose and lactate+lipid and show regional differences in the time courses, especially for the glucose signal. **(J–M)** Time courses for the labeled metabolite and water (HDO) concentrations in the brain, scaled to the pre-injection water amplitude. The signals from labeled glutamine+glutamate and lactate+lipid were measured as combined peaks due to spectral overlap (Glx and LacLip respectively). The injection period for intravenous glucose is highlighted as a gray area. Spectroscopy during injection is grouped into 5 segments of 60 s each.

The combined lactate and lipid signal remained constant throughout (Figure 3C, F). Normalized 2H-water peaks (Figure 3A, D) suggested minimal change in water signal throughout the time course, unlike the increase over time typically seen when ^2^H-glucose is administered orally (6).

### Brain

Unlocalized brain spectroscopy revealed a steady accumulation of glucose during the injection period, followed by a decline (Figure 1D). Labeled Glx was detectable and increased throughout the acquisition, demonstrating cerebral metabolism of the injected glucose. The deuterated water signal rose by an average of 9% over the whole study, whereas the volume-averaged concentrations of glucose and Glx reached maxima of 1.5 ± 0.2 mM and 2.9 ± 0.4 mM, respectively (mean ± SD, n = 7; Figure 3J–M). The glucose signal decreased more slowly in the brain compared to the abdomen (Figure 3B,E,H). The combined lactate+lipid peak (LacLip; 1.3 ppm) rose 1.2-fold (95% CI 1.16–1.25) after injection. As lactate and lipid overlap, the peak is reported as LacLip and not attributed to lactate alone. These findings were consistent across all participants: Figure 3J–M.

Glx increased after the start of injection throughout the acquisition. An uptake and clearance model was used to fit the glucose time courses with a model time to peak of 17.1 min (CI: 15.8–18.5; SI Appendix: Table S4). The glucose time to peak tended to increase with age (exploratory; Spearman ρ = 0.96, exact p = 0.003, p_holm_ = 0.056; n = 7; SI Appendix, Fig. S2) but not with weight or body mass index.

The glucose and Glx signals were detectable using MRSI: Figure 4 illustrates the averaged spectral data from the right cerebral hemisphere and a single voxel in the left hemisphere (Volunteer 13). A consistent increase in Glx was evident across both regions despite the glucose signal remaining uniform throughout these regions. The localized spectroscopy demonstrated temporal changes which were congruent with the results obtained using unlocalized methods. Spatially localized MRSI also showed consistent metabolic activity in both hemispheres of the brain.

**Figure 4.**
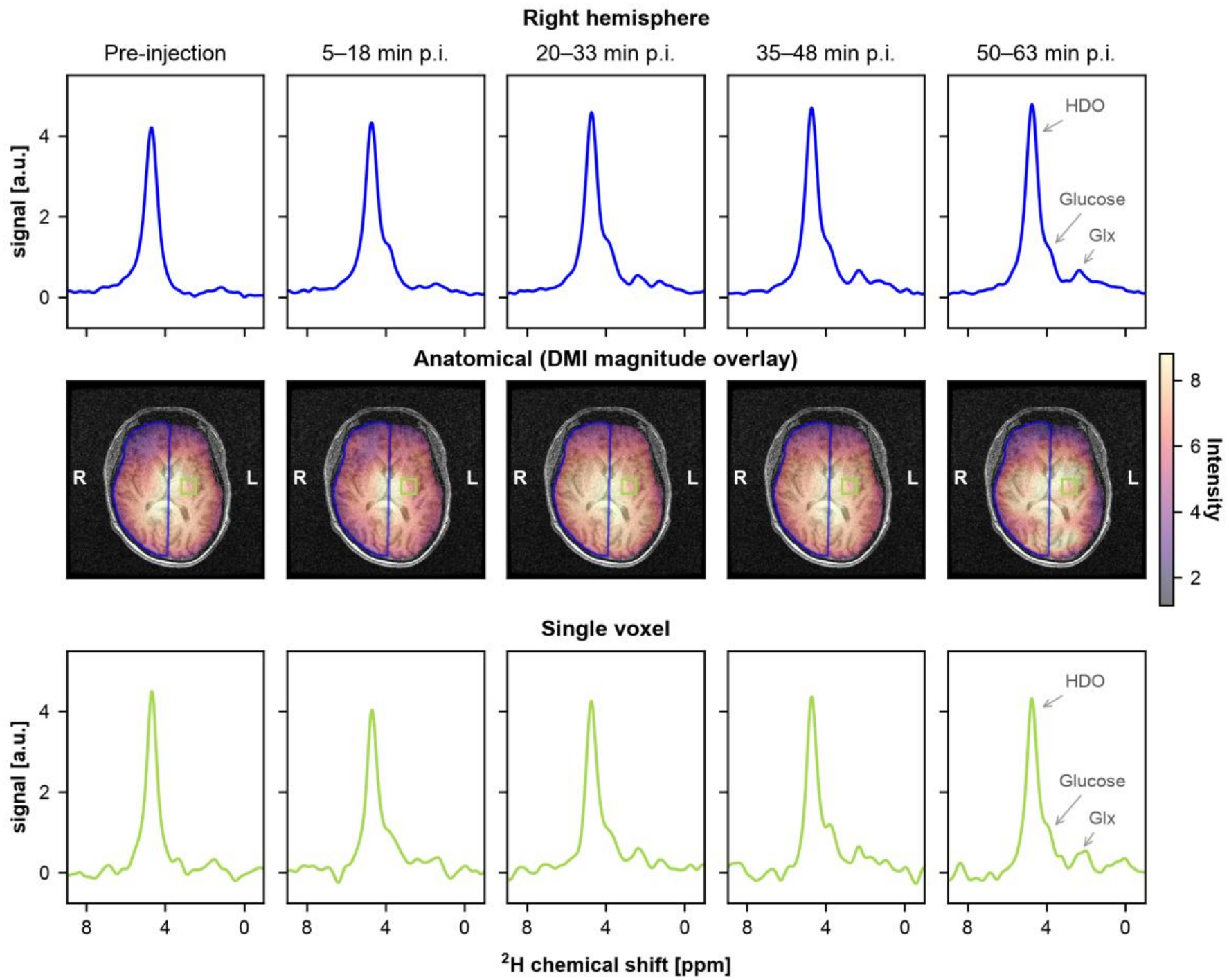
The top and bottom row show zero-filled, line-broadened and phased spectra averaged across the entire right hemisphere (∼890 mL) or a single voxel in the left hemisphere (nominal volume 6.6 mL) respectively. The middle row shows the axial interpolated magnitude signal of the deuterium metabolic imaging (DMI) acquisition overlaid on T_1_w-imaging of a healthy man aged 51– 55 years (volunteer 13).

Spatially resolved MRSI (SI Appendix, Fig. S3: A, liver; B, heart; C, brain) reproduced the dynamics observed with unlocalized spectroscopy for all regions. Signal dropout was observed in the posterior liver and the left ventricular free wall in all metabolite maps at all time points, consistent with the limited penetration depth and sensitive area of the surface coil rather than regional metabolic differences (SI Appendix, Fig. S3A,B).

### Signal-to-Noise Ratio

SNR, defined as the fitted peak amplitude divided by the noise standard deviation, was lower after intravenous than after oral administration in the brain (Figure 5A–C). Taking each metabolite at the time point of its highest SNR in the unlocalized brain spectra, peak SNR after i.v. injection (n = 7) was lower than the equivalent SNR after a 40 g oral dose (n = 15; SI Appendix, Table S2) by 28% for HDO (39.6 vs 55.1; 95% CI: 20–35%), 60% for glucose (9.0 vs 22.7; CI 50–68%) and 59% for Glx (4.1 vs 10.0; CI 49–68%); p_holm_ < 0.001 for all three. Peak SNR for glucose and HDO was reached earlier after intravenous injection (glucose 22 ± 6 min, HDO 50 ± 17 min) compared to drinking (91 ± 10 min, the last acquisition point of the post-ingestion series). Normalized to the administered dose (8 g i.v. versus 40 g oral), peak SNR per gram of glucose was 2.0-fold higher after injection for both glucose (CI: 1.6–2.5) and Glx (CI: 1.6–2.6).

**Figure 5.**
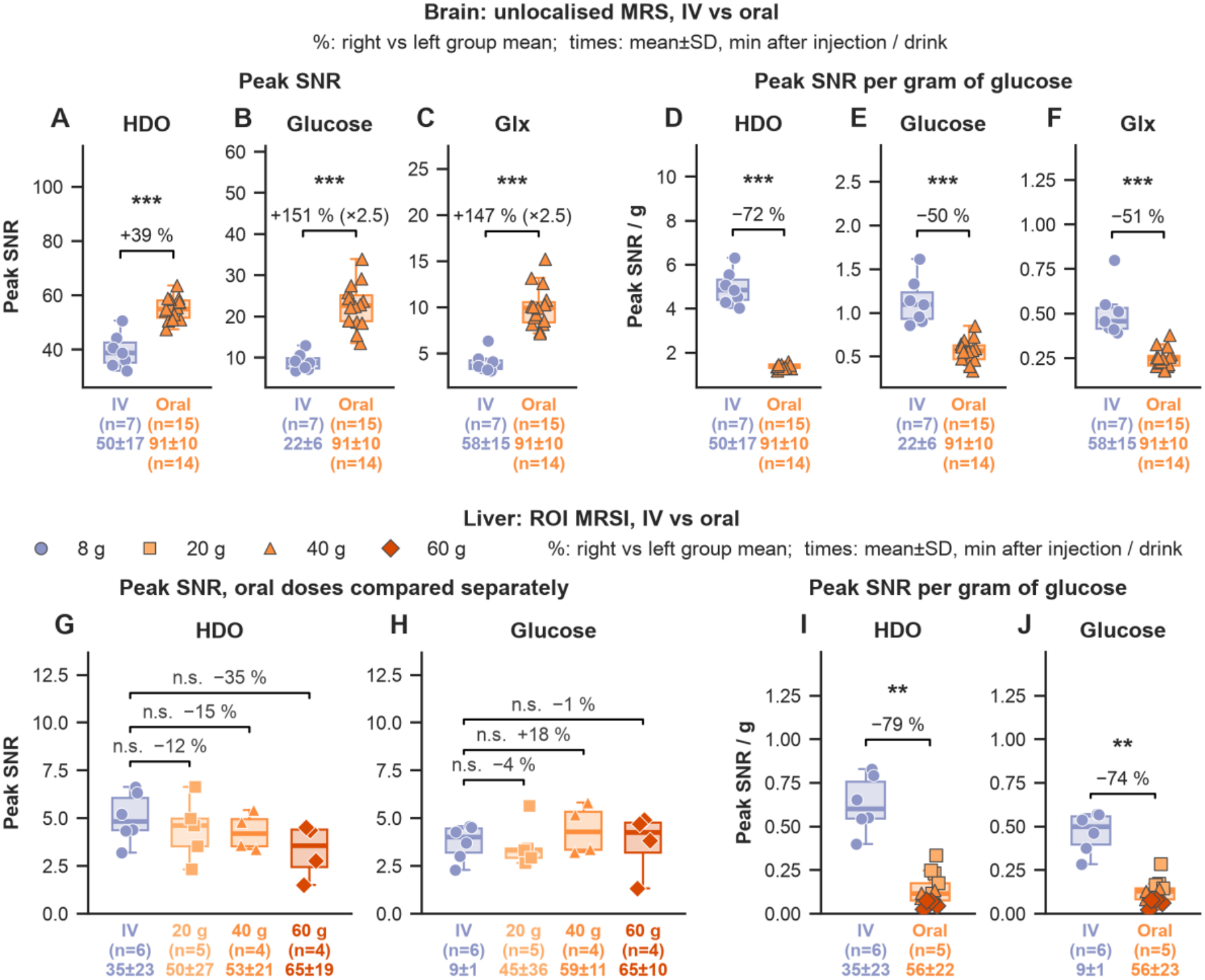
Peak SNR after intravenous (8 g) and oral glucose. Top: unlocalized brain MRS (intravenous: n = 7; 40 g oral: n = 15). Bottom: liver ROI MRSI (intravenous: n = 6; oral: 13 sessions in 5 volunteers, 20, 40 or 60 g). A–C, G, H: peak SNR; D–F, I, J: peak SNR per gram of administered glucose. Boxes show median and interquartile range, dots single sessions and stars the permutation p_holm_ (** p < 0.01; *** p < 0.001; n.s.: not significant) and percentages the difference of the group means (right vs. left group). Below each group n and mean ± SD time of the peak SNR after injection (i.v.) or after the drink (oral) are listed.

In the liver (intravenous, n = 6; oral data from a previous study (6): 5 volunteers, 13 sessions, 20– 60 g), the peak SNR did not differ significantly between the two routes for glucose (3.7 vs. 3.8; ratio: 0.97; CI: 0.67–1.38; p = 0.86) or water (5.0 vs. 3.9, ratio: 1.28; CI: 0.86–1.91; p = 0.20), and none of the three oral doses differed from i.v. when compared separately (Figure 5G,H). When controlling for the quantity of glucose used in each experiment, peak SNR was 3.8-fold higher for glucose after injection (CI: 2.7–5.5; p = 0.009; Figure 5I,J). The unlocalized abdominal spectra revealed that peak glucose SNR was lower after the i.v. administration (8.6 vs. 12.1, ratio: 0.71; CI 0.37–1.40; p = 0.23), reached after 14 ± 3 min compared with 41–53 min after oral administration, and was 2.9-fold higher per gram of glucose (CI: 1.6–4.9; p = 0.006).

The SNR time courses (SI Appendix, Fig. S4) show the different kinetics between organs and administration routes. In the brain, glucose SNR after injection peaked early and then declined, whereas Glx SNR increased until the end of the acquisition, in line with the continuing Glx increase after oral glucose reported at 7 T (13). After oral administration, the SNR of all three metabolites was still increasing at the last acquisition. In the liver, glucose SNR after injection was highest in the first series and fell to less than half by 49 ± 7 min, while after oral administration it built up over 30–60 min before reaching a plateau; water SNR changed little over the acquisition for all routes.

## Discussion

Intravenous ^2^H-glucose (8 g) produced detectable glucose signal in the liver, heart and brain, and demonstrated downstream metabolism to ^2^H-Glx in the brain. The dose of 8 g was given over 5 min (∼0.027 g/s), approximately one quarter of the total dose used in a standard intravenous glucose tolerance test (14) which is typically 0.5 g/kg (max. 35 g) in a 25% solution injected over 3 min, i.e. up to 0.194 g/s. Future studies could increase the injected dose and/or rate and can test this in patient groups such as those with diabetes. Because SNR is expected to increase with the administered dose, a higher injected dose should be considered where more SNR is desirable. The brain glucose signal peaked about 17–22 min after the start of injection, whereas Glx increased throughout the acquisition, demonstrating that downstream metabolism is best imaged at later time points after injection. Although blood glucose did not change significantly between the measurements before injection and after imaging, the latter was taken a mean of 83 ± 14 min after injection, so a transient change immediately following injection cannot be excluded.

The detection of ^2^H-Glx in the brain shows that the method can detect downstream metabolism of the injected glucose at this dose (Glx labeling reflects TCA cycle activity and subsequent metabolism to Glx). Although ^18^F-FDG PET is significantly more sensitive than DMI, it detects only glucose transport and phosphorylation and cannot distinguish differential downstream cellular metabolism (15). A distinct lactate peak could not be separated from lipid in the healthy brain: however, the combined lactate+lipid peak increased 1.2-fold after injection, and over this time scale the increase is likely to reflect labeled lactate from downstream metabolism. Because the subject was not repositioned between the baseline and post-injection acquisitions, the pre-injection spectrum could be subtracted directly from the post-injection spectra to isolate the labeled lactate signal; this is more difficult after oral administration, where the subject must be repositioned. Future studies can explore whether increased lactate signal is detectable with this dose in disease.

The abdominal time course data showed a more rapid clearance of glucose within the first hour compared to oral administration (6). This may reflect rapid uptake of the labeled glucose from the blood pool, but vascular and tissue ^2^H-glucose signal could not be separated at the spatial resolution used here. Incorporation of glucose into glycogen in the liver may contribute to signal loss, as ^2^H-labeled glycogen is not detectable *in vivo* (16). Glx was not fitted in the abdomen because no consistent peak was seen at the expected chemical shift, in agreement with studies at 7 T (11).

The glucose signal decreased more slowly in the brain than in the abdomen (Figure 3B,E,H). Glucose crosses the blood-brain barrier by reversible and saturable transport with a half-saturation constant of 1.5–3.5 mM (17). Because glucose on both sides of the barrier competes for the same transporter, brain glucose follows plasma glucose almost linearly in the physiological range, albeit at a lower concentration (17). The rise in plasma glucose from an 8 g bolus is not expected to exceed the conditions required for this to remain true and therefore the intravenous bolus may have transiently raised the total intracerebral glucose concentration, as well as the labeled pool. As blood glucose was measured only before and after imaging, these data cannot determine whether the slow cerebral decline reflects a slowly equilibrating brain glucose pool or simply the time course of plasma glucose. Proton MRS can detect deuterated glucose indirectly and could be used in the future to probe both the labeled and unlabeled glucose pools (18). Combined with frequent blood sampling and imaging over several hours after injection, this approach could be used to explain the mechanism behind these findings. Intravenous ^2^H-glucose could then be used to both probe and to perturb brain glucose, which may phenotype cerebral glucose metabolism more accurately.

A key advantage of intravenous ^2^H-glucose over oral administration for abdominal DMI is the absence of a dominant gastrointestinal signal. While signal contamination can be avoided in some organs using a carefully positioned surface coil (6,19), a strong gastric/duodenal glucose signal can otherwise limit the measurement of metabolism in adjacent organs. Because baseline and post injection signal were acquired without repositioning the patient, metabolic quantification could be undertaken more easily, allowing easier intra- and inter-patient comparisons without the need for image registration and/or normalization, which is required after oral administration (6). Additionally, this approach could reduce exam time and cost. At the time this work was undertaken, the total cost of the intravenous preparation (8 g of clinical trial grade ^2^H_2_-glucose together with sterile preparation and full pharmacy support) was approximately 60% of the cost of a 40 g oral dose (microbiological and pyrogen tested grade). This cost did not include cannulation, the injector pump or staff time.

The main limitation of this approach is reduced sensitivity in the brain, where peak SNR for metabolites was ∼2.5-fold lower than after a 40 g oral dose, although it was obtained with one fifth of the glucose and therefore the intravenous approach provided an equivalent 2.0-fold higher SNR per gram. In the liver, peak glucose SNR did not differ significantly from that acquired after 20–60 g given orally but peaked within minutes of injection and decayed over the following hour, whereas the oral signal increased over 30–60 min (Figure 5 and SI Appendix, Fig. S4). In the brain studies using the oral dose, the maximum signal was detected during the last acquisition, so the true oral maximum may not have been reached. Acquisition and analysis were identical between routes, so we attribute the higher peak HDO SNR after oral administration in the brain to label transfer from glucose to water: the 40 g dose and the longer time interval before the peak SNR is reached allows more deuterium to be released into the body water pool through glucose metabolism, as shown previously (13).

In future oncological studies, this baseline subtraction may enable the detection of ^2^H-lactate in both the brain and abdomen. Frequent blood sampling, or an image-derived arterial input function derived from a large vessel, could help clarify the vascular contribution toward the signal. In addition, the injection rate and dose could be optimized for a range of clinical scenarios.

## Conclusion

In this study we have demonstrated that the intravenous administration of ^2^H-glucose is feasible as an alternative administration route for Deuterium Metabolic Imaging. The ^2^H-glucose dose was sufficient to generate signal across multiple organs, and to demonstrate downstream oxidative metabolism to ^2^H-Glx in the brain. This approach could provide a faster, more reproducible and more cost-effective alternative to oral administration that eliminates contamination from the stomach and could be used clinically and at scale.

## Materials and Methods

### Study Design

This prospective, single-center feasibility study recruited and imaged thirteen healthy volunteers (mean age ± SD: 45 ± 16 years; male:female 6:7, Table 1) at Cambridge University Hospitals NHS Foundation Trust (Addenbrooke’s Hospital), Cambridge, UK between July and December 2025. The study was approved by a local research ethics committee (references: 23/YH/0127 and 15/EE/0255). For the SNR comparison, existing oral datasets were used (see Comparison with Oral Administration). All volunteers provided written informed consent and underwent standard clinical screening and examination before imaging. Before receiving the injection, volunteers fasted for 6 h, which is similar to a typical clinical ^18^F-FDG PET protocol. Volunteers were imaged pre-injection and then over approximately one-hour post-injection of ^2^H_2_-glucose. Blood pressure, heart rate, blood oxygen saturation, and blood glucose level (Figure 1B) were recorded before and immediately after imaging.

**Table 1.** Participant Overview.

| **Volunteer ID** | **Scan Area** | **Sex** | **Age<br>(years)** | **Height<br>(cm)** | **Weight<br>(kg)** | **BMI<br>(kg/m<sup>2</sup>)** |
|---|---|---|---|---|---|---|
| Volunteer 1 | Abdomen | Male | 71–75 | 157 | 56 | 22.7 |
| Volunteer 2 | Abdomen | Male | 61–65 | 181 | 74 | 22.6 |
| Volunteer 3 | Abdomen | Female | 36–40 | 165 | 75 | 27.7 |
| Volunteer 4 | Abdomen | Female | 56–60 | 170 | 91 | 31.5 |
| Volunteer 5 | Abdomen | Male | 31–35 | 179 | 69 | 21.5 |
| Volunteer 6 | Abdomen | Female | 56–60 | 169 | 68 | 23.8 |
| Volunteer 7 | Brain | Female | 26–30 | 168 | 60 | 21.3 |
| Volunteer 8 | Brain | Female | 56–60 | 155 | 64 | 26.6 |
| Volunteer 9 | Brain | Male | 36–40 | 179 | 74 | 23.1 |
| Volunteer 10 | Brain | Female | 31–35 | 166 | 51 | 18.4 |
| Volunteer 11 | Brain | Male | 31–35 | 172 | 73 | 24.5 |
| Volunteer 12 | Brain | Female | 21–25 | 154 | 63 | 26.4 |
| Volunteer 13 | Brain | Male | 51–55 | 173 | 83 | 27.6 |

BMI - Body Mass Index

### Intravenous ^2^H-glucose

Eight grams (8 g) of [6,6’-^2^H_2_]glucose (CK Isotopes Limited, Leicester, UK; CTM Grade) was dissolved in 80 ml of water for injection and underwent sterile filtration. 10% glucose solution was injected into the cephalic or median cubital vein using an injector pump (Medrad Spectris Solaris EP, Bayer AG, Leverkusen, Germany) at 0.27 ml/s and flushed with 12 ml saline at 2 ml/s (total time 5 min) while the volunteer was in the scanner. Acquisition and injection were started at the same time.

### ^2^H-MR Spectroscopy and Imaging

Volunteers were imaged supine on a 3 T MRI scanner (SignaPremier, GE HealthCare, Waukesha, WI) feet-first for abdominal imaging and head-first for brain imaging. Acquisition details are listed in SI Appendix, Table S5, following the MRSinMRS checklist (20).

#### Body Imaging

A 20×30 cm^2^ ^2^H-transmit-receive surface coil (RAPID Biomedical, Rimpar, Germany) was sited to cover the liver and lower heart. An axial *T*_1_-weighted dual-echo volume was acquired for coregistration using a 30-channel anterior array combined with the 60-channel posterior array in the patient table (GE HealthCare, Waukesha, WI; 120 slices; slice thickness: 3.79 mm; FOV: 48 cm; FA: 12°; TEs: 1.1/2.2 ms; TR 3.96 ms). During the injection, a series of unlocalized ^2^H-MR spectra were collected (^2^H-MRS). Subsequently, Hamming-filtered density-weighted spectroscopic images (^2^H-MRSI: nominal grid size 16×16×16; 1678 interleaves; FOV: 40 cm; FA: 60°; TE: 0.7 ms; TR: 250 ms; averages: 1; scan time: 7 min) were interleaved with unlocalized MRS over ∼60 min (Figure 1A). The sensitive volume of the coil did not extend over the heart in one volunteer (Volunteer 6) because of the limited coverage area of the coil.

#### Brain Imaging

Volunteers were placed in a ^2^H-transmit-receive birdcage head coil (PulseTeq, Chobham, UK). Axial T_1_-weighted anatomical images were acquired using the built-in body coil (100 slices; slice thickness: 4 mm; FOV: 25.6 cm; FA: 8°; TE: 2.9 ms; TR: 7.12 ms). As with the abdominal imaging, unlocalized ^2^H-MRS were interleaved with MRSI (FOV: 30 cm; averages: 2; scan time: 14 min; other parameters as above) for approximately one hour post-injection (Figure 1A). In the oral comparison cohort, 40 g ^2^H_2_-glucose dissolved in water was ingested. A single brain MRSI (as above; averages: 4; scan time: 28 min) was acquired ∼60 min post-ingestion, preceded and followed by unlocalized MRS.

### Data Processing and Analysis

MRSI data were zero-filled spatially (abdomen: 20×20×20; brain: not zero-filled) and spectra were fitted automatically using AMARES (21,22). The processing pipeline made use of dcm2niix (23), HD-BET (24) and nibabel (25) among other typical Python packages. Fitting prior knowledge included three peaks (^2^H-water, ^2^H-glucose, and ^2^H-lipid+lactate which were combined given spectral overlap; SI Appendix, Tables S6 and S7). In the brain, the combined ^2^H-glutamine-glutamate (Glx) peak was also fitted. AMARES peak areas were used to evaluate the contributions of each metabolite and concentrations were calculated similarly to previously published work (13):

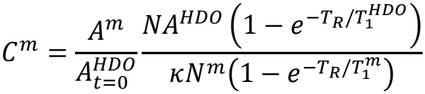

with *C*^*m*^: concentration of the metabolite; *A*^*m*^: amplitude of the metabolite; *NA*^*HDO*^: natural abundance of HDO; *N*^*m*^: effective number of deuterium labels per metabolite molecule; 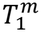 longitudinal relaxation time of the metabolite; and κ: scaling constant (T1 values, labels per molecule, flip-angle correction and κ are given in SI Appendix, Table S8). The unlocalized brain signal comes from the whole sensitive volume of the head coil, so concentrations are volume-averaged and account for label loss through the effective number of labels per molecule but are not corrected for tissue fractions; they allow comparison between time points rather than representing absolute tissue concentrations.

For display, the matrix size was interpolated to 128×128 in-plane and spectra zero-filled by a factor of 4, line-broadened by 7.5 Hz and phased.

### Comparison with Oral Administration

SNR after intravenous injection was compared with two previously acquired oral-administration datasets. The brain comparison used 15 healthy volunteers (mean age ± SD: 56 ± 13 years; male:female 7:8; SI Appendix, Table S2) who received 40 g of oral ^2^H_2_-glucose (unlocalized MRS before and after a single MRSI, as described above). The abdominal comparison used 13 sessions in 5 volunteers from our previous study (6) who received 20, 40 or 60 g (SI Appendix, Table S1). For each fitted peak, SNR was calculated as the amplitude divided by the standard deviation of the noise (21), estimated from the last 10% of the points of the FID (zero-padded points excluded); for MRSI, the SNR of a liver ROI was the median SNR of the voxels within that ROI. Peak SNR was the maximum over the post-injection (i.v.) or post-ingestion (oral) series, and SNR per gram was the peak SNR divided by the administered dose. Ratios were calculated as the group SNR means for the intravenous doses divided by the oral ones with 95% Welch confidence intervals. The number of averages was the same in all groups. The experimental setup (scanner, coil, sequence and acquisition parameters) and the data analysis were identical for the intravenous and oral datasets. The brain comparison used unlocalized MRS only. Brain MRSI was not used because it was acquired with different numbers of averages (2 for i.v., 4 for oral).

### Kinetic Analysis of the Brain Data

For each volunteer, the AMARES amplitudes of ^2^H-glucose, ^2^H-Glx, HDO and the combined ^2^H-lactate+lipid peak (LacLip) in the unlocalized brain spectra, including the one-minute segments during injection, were divided by their pre-injection amplitude to derive a fold change. For display in Figure 3A–I, the time courses were instead normalized to the first post-injection time point. The glucose time courses were fitted with an uptake and clearance model, 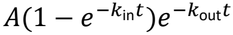 , from which the time to peak was derived (SI Appendix, Table S4). Results are given as mean and 95% confidence interval (t distribution) over the seven volunteers. Associations of the glucose time to peak with age, weight, body mass index, heart rate and mean arterial pressure were tested exploratorily with Spearman correlation, with Holm adjustment across all 20 tests (glucose and Glx; model and empirical time to peak; five covariates).

### Statistical Analysis

To evaluate difference in blood glucose concentration a paired sample t-test (SciPy: v. 1.18.1) was used with p < 0.05 as the significance level, and the mean paired difference is reported with its 95% confidence interval. For the intravenous and oral comparison, groups were compared using the difference and ratio of means with 95% confidence intervals (Welch interval), Hedges g, and an exact permutation test, with Holm adjustment across metabolites. Although p values are reported, this exploratory study was not powered to detect differences between groups.

## Data Availability

All data produced in the present study are available upon reasonable request to the authors

## Data, Materials, Software Availability and Use of Generative AI

Data generated or analyzed during the study are available from the corresponding author by request. Claude (Anthropic) was used to assist with writing analysis code and with editing the manuscript.

## Acknowledgments

This research was funded by Cancer Research UK (CRUK, C19212/A27150) and supported by the Cancer Research UK Cambridge Centre. The authors also acknowledge support from the CRUK National Cancer Imaging Translational Accelerator (NCITA, C22479/A28667). This work was also supported by the UK MS Society (grant reference: 223). MAM acknowledges support from the Cambridge Experimental Cancer Medicine Centre. MC acknowledges support from the Wellcome Trust (208363/A/17/Z). SB is supported by the Lundbeck Foundation. FAG has funding from the Canadian Institute for Advanced Research (CIFAR). This research was supported by the National Institute for Health and Care Research (NIHR) Cambridge Biomedical Research Centre (NIHR203312). The views expressed are those of the authors and not necessarily those of the NIHR or the Department of Health and Social Care.

