## Supplementary Information for "Intravenous administration of deuterium-labeled glucose for metabolic MRI of the human brain, heart and liver"

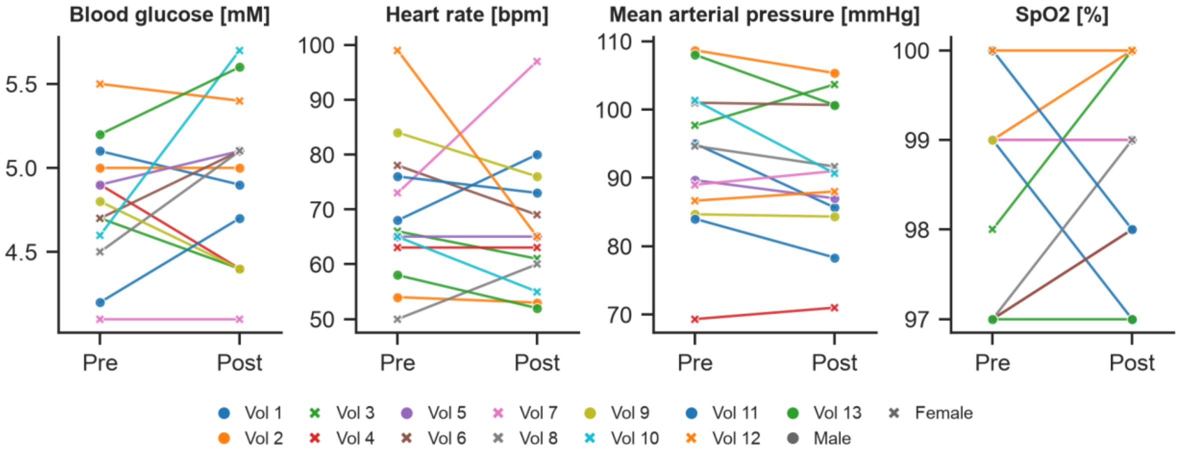



**Figure S1.** Blood glucose, heart rate, mean arterial pressure and $SpO_2$ before and after the scan; one line per volunteer, colored and numbered as in the main figures (volunteers 1 to 6: abdomen; 7 to 13: brain); marker shape gives the sex (circle: male; cross: female).

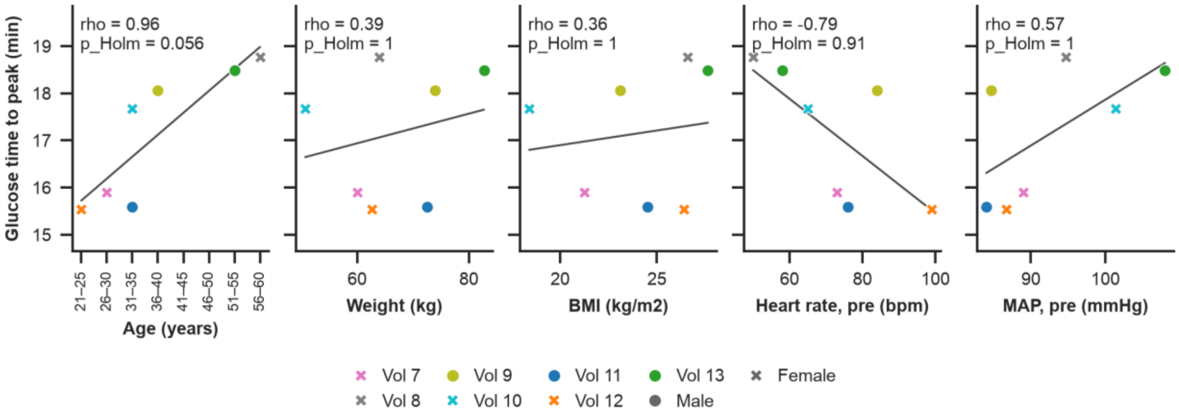



**Figure S2.** Glucose time to peak (brain, i.v.) against age, weight, BMI, heart rate and mean arterial pressure before the injection, with the linear trend line; one point per brain volunteer, colored and numbered as in the main figures (marker shape: circle male, cross female). Spearman rho and Holm-adjusted exact p are given in each panel. Age is shown in 5-year bands; rho, p and the trend line were calculated from the exact ages.

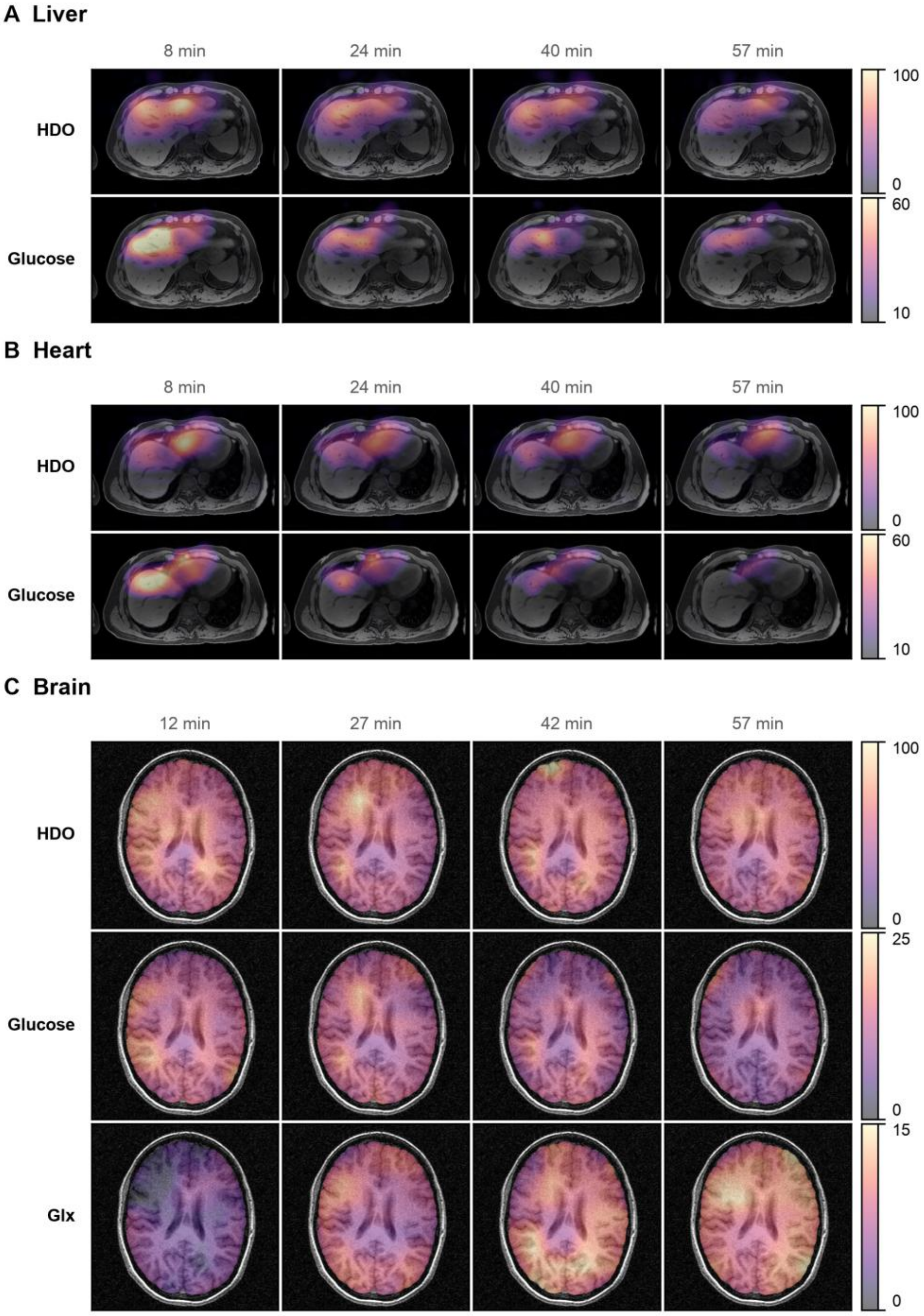


**Figure S3.** Time development of metabolites across regions from spectral fitting of MRSI data as an overlay on anatomical axial $T_1$w images. **A** and **B** show deuterated water (HDO) and $^2H$-glucose maps superimposed on anatomical images of a healthy man aged 71–75 years (Volunteer 1) in the liver and the heart, respectively. **C** shows HDO, $^2H$-glucose and combined $^2H$-glutamine-glutamate (Glx) maps superimposed on anatomical images of a healthy woman aged 26–30 years (Volunteer 7) in the brain. Signal dropout in the posterior liver and left ventricular wall of the heart is due to the penetration depth and sensitive area of the surface coil. Scaling of the overlay is shown in arbitrary units, normalized to HDO amplitude and varies across body areas and metabolites.

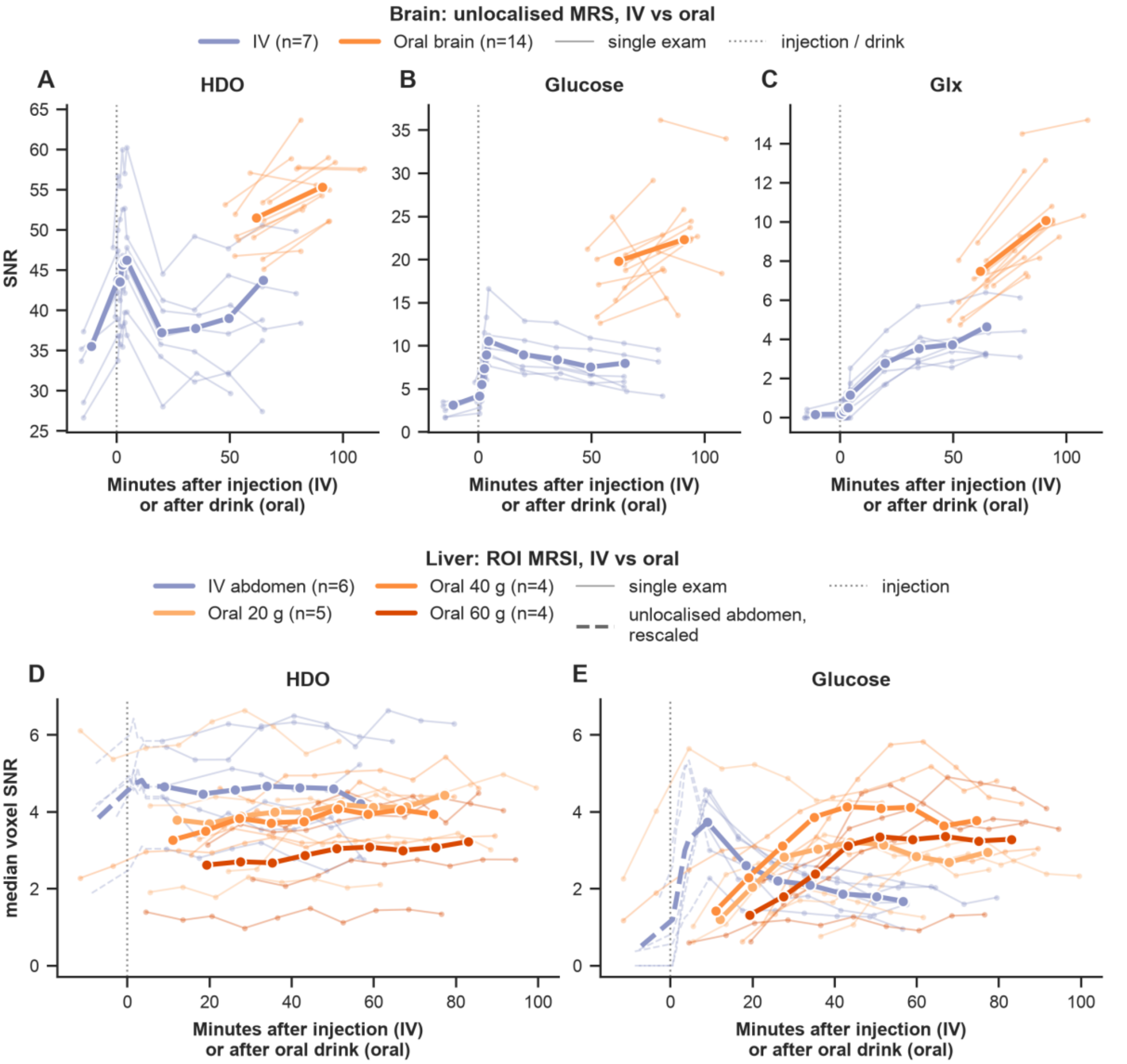


**Figure S4.** SNR time courses after intravenous (8 g) and oral glucose. Top: unlocalized brain MRS, bottom: liver ROI MRSI (oral exams colored by dose). Thin lines are single exams, bold lines the mean per time point (at least three exams). Time in minutes after injection (i.v.) or after the drink (oral).

**Table S1.** Participant overview, oral glucose cohort, abdomen (used in the SNR comparison with the i.v. cohort; data from Wodtke et al., Invest. Radiol. 61, 1–9 (2026)): one row per visit with glucose dose, sex, age, height, weight and BMI.

| Volunteer ID | Visit | Glucose Dose (g) | Sex | Age (years) | Height (cm) | Weight (kg) | BMI ($kg/m^2$) |
|---|---|---|---|---|---|---|---|
| Volunteer 1 | 1 | 60.0 | Male | 26–30 | 192 | 87.0 | 23.6 |
| Volunteer 1 | 2 | 40.0 | Male | 26–30 | 192 | 87.0 | 23.6 |
| Volunteer 1 | 3 | 20.0 | Male | 26–30 | 192 | 87.0 | 23.6 |
| Volunteer 2 | 1 | 20.0 | Male | 26–30 | 189 | 108.0 | 30.2 |
| Volunteer 2 | 2 | 60.0 | Male | 26–30 | 189 | 107.2 | 30.0 |
| Volunteer 3 | 1 | 40.0 | Male | 21–25 | 187 | 80.0 | 22.9 |
| Volunteer 3 | 2 | 60.0 | Male | 21–25 | 187 | 80.0 | 22.9 |
| Volunteer 3 | 3 | 19.6 | Male | 21–25 | 187 | 78.2 | 22.4 |
| Volunteer 4 | 1 | 40.9 | Female | 26–30 | 164 | 54.5 | 20.3 |
| Volunteer 4 | 2 | 13.5 | Female | 26–30 | 164 | 54.0 | 20.1 |
| Volunteer 5 | 1 | 33.5 | Male | 26–30 | 184 | 67.0 | 19.8 |
| Volunteer 5 | 2 | 50.2 | Male | 26–30 | 184 | 66.9 | 19.8 |
| Volunteer 5 | 3 | 17.0 | Male | 26–30 | 184 | 68.0 | 20.1 |

BMI = body mass index. Weight and BMI are those of the respective visit.

**Table S2.** Participant overview, oral glucose cohort, brain (used in the SNR comparison with the i.v. cohort): sex, age and weight.

| Volunteer ID | Sex | Age (years) | Weight (kg) |
| --- | --- | --- | --- |
| Volunteer 1 | Female | 61–65 | 55.0 |
| Volunteer 2 | Male | 41–45 | 120.0 |
| Volunteer 3 | Female | 26–30 | 53.0 |
| Volunteer 4 | Male | 46–50 | 91.0 |
| Volunteer 5 | Female | 56–60 | 76.0 |
| Volunteer 6 | Male | 66–70 | 61.0 |
| Volunteer 7 | Female | 46–50 | 87.0 |
| Volunteer 8 | Female | 36–40 | 81.0 |
| Volunteer 9 | Male | 71–75 | 57.0 |
| Volunteer 10 | Female | 51–55 | 63.0 |
| Volunteer 11 | Male | 61–65 | 81.0 |
| Volunteer 12 | Female | 76–80 | 57.0 |
| Volunteer 13 | Female | 51–55 | 60.0 |
| Volunteer 14 | Male | 71–75 | 77.0 |
| Volunteer 15 | Male | 51–55 | 101.0 |

**Table S3.** Pre- and post-scan blood glucose and vital signs: mean values, change, 95% CI and paired t-test p.

| Quantity | n | Pre | Post | Change | 95% CI | p (paired t-test) |
| --- | --- | --- | --- | --- | --- | --- |
| Blood glucose (mM) | 13 | 4.78 | 4.92 | 0.13 | -0.15 to 0.41 | 0.32 |
| Heart rate (bpm) | 13 | 69.15 | 66.85 | -2.31 | -10.53 to 5.92 | 0.55 |
| Mean arterial pressure (mmHg) | 13 | 93.05 | 90.62 | -2.44 | -5.36 to 0.49 | 0.095 |
| $SpO_2$ (%) | 11 | 98.36 | 98.64 | 0.27 | -0.63 to 1.18 | 0.52 |

**Table S4.** Kinetic model parameters by region and metabolite, mean (95% CI) over the usable fits (rates in 1/h, time to peak in minutes after the injection). The rise (k_in and time to peak) of the liver and heart ROI fits is taken from the unlocalized abdomen fit for each volunteer; only k_out is specific to the ROI. The liver row therefore repeats the unlocalized row, whereas the heart row differs slightly because it is averaged over five volunteers (no heart coverage in Volunteer 6).

| Region | Metabolite | Fits | Used | k_in (1/h) | k_out (1/h) | Time to peak (min) | $R^2$ |
| --- | --- | --- | --- | --- | --- | --- | --- |
| Brain | Glucose | 7 | 7 | 9.17 (7.81 to 10.5) | 0.769 (0.429 to 1.11) | 17.1 (15.8 to 18.5) | 0.908 (0.878 to 0.939) |
| Brain | Glx | 7 | 7 | 1.67 (0.194 to 3.15) | 0.577 (0.395 to 0.759) | 68.5 (57.1 to 79.8) | 0.985 (0.974 to 0.997) |
| Abdomen | Glucose | 6 | 6 | 25.6 (19.3 to 31.8) | 1.15 (0.642 to 1.66) | 7.83 (6.04 to 9.62) | 0.858 (0.818 to 0.897) |
| Liver | Glucose | 6 | 6 | 25.6 (19.3 to 31.8) | 2.35 (1.35 to 3.35) | 7.83 (6.04 to 9.62) | 0.851 (0.76 to 0.943) |
| Heart | Glucose | 5 | 5 | 26.9 (20 to 33.8) | 2.67 (-0.574 to 5.91) | 7.67 (5.36 to 9.98) | 0.89 (0.814 to 0.965) |

**Table S5.** MRSinMRS checklist (minimum reporting standards for in vivo MRS) for the MRS and MRSI acquisitions of this study, one column per acquisition. All $^2H$ sequences were constructed using the GE fidall pulse sequence package.

| Site (Name or Number) | Brain MRS | Brain MRSI | Abdomen MRS | Abdomen MRSI |
| --- | --- | --- | --- | --- |
| **1. Hardware** | | | | |
| a. Field strength [T] | 3 | | | |
| b. Manufacturer | GE HealthCare | | | |
| c. Model (software version if available) | SIGNA Premier (software MR30.1_R01_2322.c) | | | |
| d. RF coils: nuclei (transmit/ receive), number of channels, type, body part | $^2H$ transmit/receive birdcage head coil (PulseTeq, Chobham, UK), 1 channel | | 20 x 30 $cm^2$ $^2H$ transmit/receive surface coil (RAPID Biomedical, Rimpar, Germany), 1 channel | |
| e. Additional hardware | $^1H$ anatomical images: built-in body coil | | $^1H$ anatomical images: 30-channel anterior array combined with the 60-channel posterior array in the patient table (GE HealthCare) | |
| **2. Acquisition** | | | | |
| a. Pulse sequence | Unlocalized pulse-acquire FID (GE fidall), 90 degree pulse | 3D density-weighted MRSI, 1678 interleaves, Hamming-filtered | Unlocalized pulse-acquire FID (GE fidall), 90 degree pulse | 3D density-weighted MRSI, 1678 interleaves, Hamming-filtered |
| b. Volume of Interest (VOI) locations | None (unlocalized): whole sensitive volume of the head coil | Whole brain (3D FOV) | None (unlocalized): whole sensitive area of the surface coil | Liver and lower heart (3D FOV) |
| c. Nominal VOI size [$cm^3$, $mm^3$] | n/a (unlocalized) | 18.75 x 18.75 x 18.75 $mm^3$ (6.6 mL nominal voxel) | n/a (unlocalized) | 25 x 25 x 25 $mm^3$ (15.6 mL nominal voxel) |
| d. Repetition Time (TR), Echo Time (TE) [ms, s] | TR 600 ms, TE 0.706 ms | TR 250 ms, TE 0.706 ms | TR 600 ms, TE 0.706 ms | TR 250 ms, TE 0.706 ms |
| e. Total number of Excitations or acquisitions per spectrum<br>In time series for kinetic studies<br>i. Number of Averaged spectra (NA) per time-point<br>ii. Averaging method (e.g. block-wise or moving average)<br>iii. Total number of spectra (acquired / in time-series) | 1 average per spectrum<br><br>i. 1<br>ii. n/a (each FID stored separately)<br>iii. 64 per series, 250 in the series acquired during the injection | 2 averages (i.v. exams), 4 averages (oral comparison exams), combined into 1 final dataset per time point | 1 average per spectrum<br><br>i. 1<br>ii. n/a (each FID stored separately)<br>iii. 64 per series, 250 in the series acquired during the injection | 1 average |

| **Site (Name or Number)** | **Brain MRS** | **Brain MRSI** | **Abdomen MRS** | **Abdomen MRSI** |
| --- | --- | --- | --- | --- |
| f. Additional sequence parameters<br>(spectral width in Hz, number of spectral points, frequency offsets)<br>If STEAM: Mixing Time (TM)<br>If MRSI: 2D or 3D, FOV in all directions, matrix size, acceleration factors, sampling method | Spectral width 5000 Hz, 2048 points, frequency offset 0 Hz | Spectral width 5000 Hz, 700 points<br>3D, FOV 300 mm in all directions, 16 x 16 x 16 grid, 1678 interleaves, density-weighted sampling, Hamming filter | Spectral width 5000 Hz, 2048 points, frequency offset 0 Hz | Spectral width 5000 Hz, 700 points<br>3D, FOV 400 mm in all directions, 16 x 16 x 16 grid (zero-filled to 20 x 20 x 20), 1678 interleaves, density-weighted sampling, Hamming filter |
| g. Water Suppression Method | None | | | |
| h. Shimming Method, reference peak, and thresholds for “acceptance of shim” chosen | GE higher-order shim based on a 3D B0 map (GE HOS, FOV 24 cm) | | None | |
| i. Triggering or motion correction method<br>(respiratory, peripheral, cardiac triggering, incl. device used and delays) | None | | | |
| **3. Data analysis methods and outputs** | | | | |
| a. Analysis software | PyAMARES (Python); pipeline with dcm2niix, HD-BET and nibabel | | PyAMARES (Python); pipeline with dcm2niix and nibabel | |
| b. Processing steps deviating from quoted reference or product | | For display: spectra zero-filled by a factor of 4, line-broadened by 7.5 Hz and phased. Matrix interpolated to 128 x 128 in-plane. | | For display: spectra zero-filled by a factor of 4, line-broadened by 7.5 Hz and phased. Spatial zero-filling to 20 x 20 x 20; matrix interpolated to 128 x 128 in-plane. |

| Site (Name or Number) | Brain MRS | Brain MRSI | Abdomen MRS | Abdomen MRSI |
| --- | --- | --- | --- | --- |
| c. Output measure (e.g. absolute concentration, institutional units, ratio) | Amplitude relative to the pre-injection amplitude (fold change); concentration (mM) referenced to the pre-injection HDO signal; SNR | Fitted amplitude maps of HDO, glucose and Glx (arbitrary units) | SNR | Fitted amplitude maps of HDO and glucose (arbitrary units); amplitude normalized to the first time point after injection in liver and heart regions; SNR (median voxel SNR of a liver ROI) |
| d. Quantification references and assumptions, fitting model assumptions | AMARES with prior knowledge of four peaks: $^2H$-water (HDO), $^2H$-glucose, Glx and lactate+lipid (Table S6). Concentrations from the equation in the main text with natural-abundance HDO of 8.64 mM; T1 values and deuterium labels in Table S8 | AMARES with prior knowledge of the peaks HDO, glucose and Glx | AMARES with prior knowledge of three peaks: $^2H$-water (HDO), $^2H$-glucose and lactate+lipid combined (Table S7) | AMARES with prior knowledge of the peaks HDO, glucose and lactate+lipid |
| **4. Data Quality** | | | | |
| a. Reported variables (SNR, Linewidth (with reference peaks)) | SNR: fitted peak amplitude divided by the standard deviation of the noise (last 10% of the FID points, zero-padded points excluded) | Not reported | SNR: as for brain | SNR of a liver ROI: median voxel SNR |
| b. Data exclusion criteria | CRLB > 20% | | | SNR < 2, CRLB > 20% |

| Site (Name or Number) | Brain MRS | Brain MRSI | Abdomen MRS | Abdomen MRSI |
| --- | --- | --- | --- | --- |
| c. Quality measures of postprocessing Model fitting (e.g. CRLB, goodness of fit, SD of residual) | CRLB | | | |
| d. Sample Spectrum | Main text Figure 1D | Main text Figure 4 | Main text Figure 1C | Main text Figure 2 |

**Table S6.** AMARES prior knowledge of the unlocalized brain MRS fits: starting values and bounds per peak. 'shared with HDO' means the parameter is fitted jointly with the HDO (water) peak. g is the line-shape parameter (0 = Lorentzian, 1 = Gaussian); it was fitted within the bounds given. The same prior knowledge was used for the fits of all seven i.v. and 15 oral brain volunteers.

| Parameter | Quantity | HDO / Water | Glucose | Glx | LacLip | Baseline |
| --- | --- | --- | --- | --- | --- | --- |
| amplitude | Start | 4 | 1 | 0.7 | 0.1 | 0.1 |
| amplitude | Bounds | >= 0 | >= 0 | >= 0 | >= 0 | >= 0 |
| chemicalshift | Start | 4.7 | 3.8 | 2.3 | 1.3 | 1.3 |
| chemicalshift | Bounds | (4.5, 4.9) | (3.6, 4.0) | (2.1, 2.5) | (1.1, 1.5) | (1.1, 1.5) |
| linewidth | Start | 10 | shared with HDO | shared with HDO | shared with HDO | 50 |
| linewidth | Bounds | (0, 100) | (0, 100) | (0, 100) | (0, 100) | (30, 100) |
| phase | Start | 0 | shared with HDO | shared with HDO | shared with HDO | shared with HDO |
| phase | Bounds | (-180, 180) | (-180, 180) | (-180, 180) | (-180, 180) | (-180, 180) |
| g | Start | 0 | shared with HDO | shared with HDO | shared with HDO | 0 |
| g | Bounds | (0, 1) | (0, 1) | (0, 1) | (0, 1) | (0, 1) |

**Table S7.** AMARES prior knowledge of the abdomen MRS and MRSI fits: starting values and bounds per peak. 'shared with HDO' means the parameter is fitted jointly with the HDO (water) peak. g is the line-shape parameter (0 = Lorentzian, 1 = Gaussian); it was fixed at 0.5 (equal mixture) for all peaks. The same prior knowledge was used for all unlocalized abdomen MRS fits and for the MRSI fits. In three volunteers, phase-tying to the HDO peak was disabled during MRSI fitting.

| Parameter | Quantity | HDO / Water | Glucose | LacLip |
| --- | --- | --- | --- | --- |
| amplitude | Start | 10 | 5 | 0.5 |
| amplitude | Bounds | >= 0 | >= 0 | >= 0 |
| chemicalshift | Start | 4.7 | 3.8 | 1.35 |
| chemicalshift | Bounds | (4.6, 4.8) | (3.7, 3.9) | (0.7, 1.4) |
| linewidth | Start | 10 | shared with HDO | 20 |
| linewidth | Bounds | (2, 50) | (2, 50) | (2, 50) |
| phase | Start | 0 | shared with HDO | shared with HDO |
| phase | Bounds | (-180, 180) | (-180, 180) | (-180, 180) |
| g | Start | 0.5 | 0.5 | 0.5 |
| g | Bounds | 0.5 | 0.5 | 0.5 |

**Table S8.** T1 relaxation times and deuterium labels per molecule used in the concentration equation. Effective deuterium labels, which account for label loss, after de Graaf et al. (R. A. de Graaf, M. A. Thomas, K. L. Behar, H. M. De Feyter, ACS Chem. Neurosci. 12, 234–243 (2021)).

| Metabolite | T1 (ms) | Deuterium labels |
| --- | --- | --- |
| HDO | 240 | 1.0 |
| Glucose | 84 | 2.0 |
| Glx | 113 | 0.6 |
| LacLip | 297 | 0.85 |

TR = 600 ms, flip angle 90 degrees, natural-abundance HDO 8.6447 mM (55.5 M water x 155.76 ppm). Tissue water content (kappa): whole brain 0.82 (Cocking et al. 2025, Sup. Table S4, after Oros-Peusquens et al. 2019).
